# A High-Affinity Peptide Nucleic Acid Aptamer Enables Cross-Platform Detection of TDP-43 from Cells to Biofluids

**DOI:** 10.64898/2026.12.07.26355857

**Authors:** Holly Spence, Markella Baklou, Fergal M. Waldron, Orjona Stella Taso, Angus Shorthouse, Tatiana Langerová, Alicia Dubinski, Kristine Roberts, Angus D. Macleod, Elsa Zacco, Gian Gaetano Tartaglia, Fiona Llamas, Marta Vallejo, Christine Vande Velde, Sergio Dall’Angelo, Jenna M. Gregory

**Affiliations:** Institute of Medical Sciences, University of Aberdeen, Aberdeen, UK; Department of Neuroscience, Université de Montréal, Montréal, Québec, Canada; Centre de Recherche du Centre Hospitalier de l’Université de Montréal (CRCHUM), Montréal, Québec, Canada; Institute of Applied Health Sciences, University of Aberdeen, Polwarth Building, Foresterhill, Aberdeen, UK; The Italian Institute of Technology, Genoa, Italy; Heriot-Watt University, Edinburgh, UK

**Keywords:** TDP-43, Peptide nucleic acid (PNA), Aptamer, Neurodegeneration, Protein detection, Translational methodology

## Abstract

TDP-43 aggregation is a defining pathological feature of amyotrophic lateral sclerosis (ALS) and related neurodegenerative diseases, yet its reliable detection across experimental systems remains challenging. Antibody-based approaches are limited by batch variability and epitope masking, often requiring antigen retrieval and reducing cross-platform utility. Here, we report a high-affinity peptide nucleic acid (PNA) aptamer that enables robust detection of TDP-43 across multiple biological contexts. The engineered aptamer (TDP-43^PNA-Apt^) shows improved binding affinity and stability relative to RNA probes and enables consistent detection using a single reagent across model systems. We detect pathological TDP-43 in human induced pluripotent stem cell-derived motor neurons after sodium arsenite treatment, in transgenic mouse tissue expressing human mutant *TDP*-43 (M337V), and in human post-mortem ALS brain tissue. Integrating the PNA aptamer into a hybrid antibody-aptamer immunoassay enables detection of TDP-43 species in human biofluids, with robust signals for pathological TDP-43 in cerebrospinal fluid and stool at low nanogram-per-millilitre concentrations, while serum predominantly contains total and not pathological TDP-43. This PNA aptamer provides a scalable platform for cross-system detection of TDP-43 spanning cellular models, animal models, human tissue and biofluids.

**Graphical Abstract:** 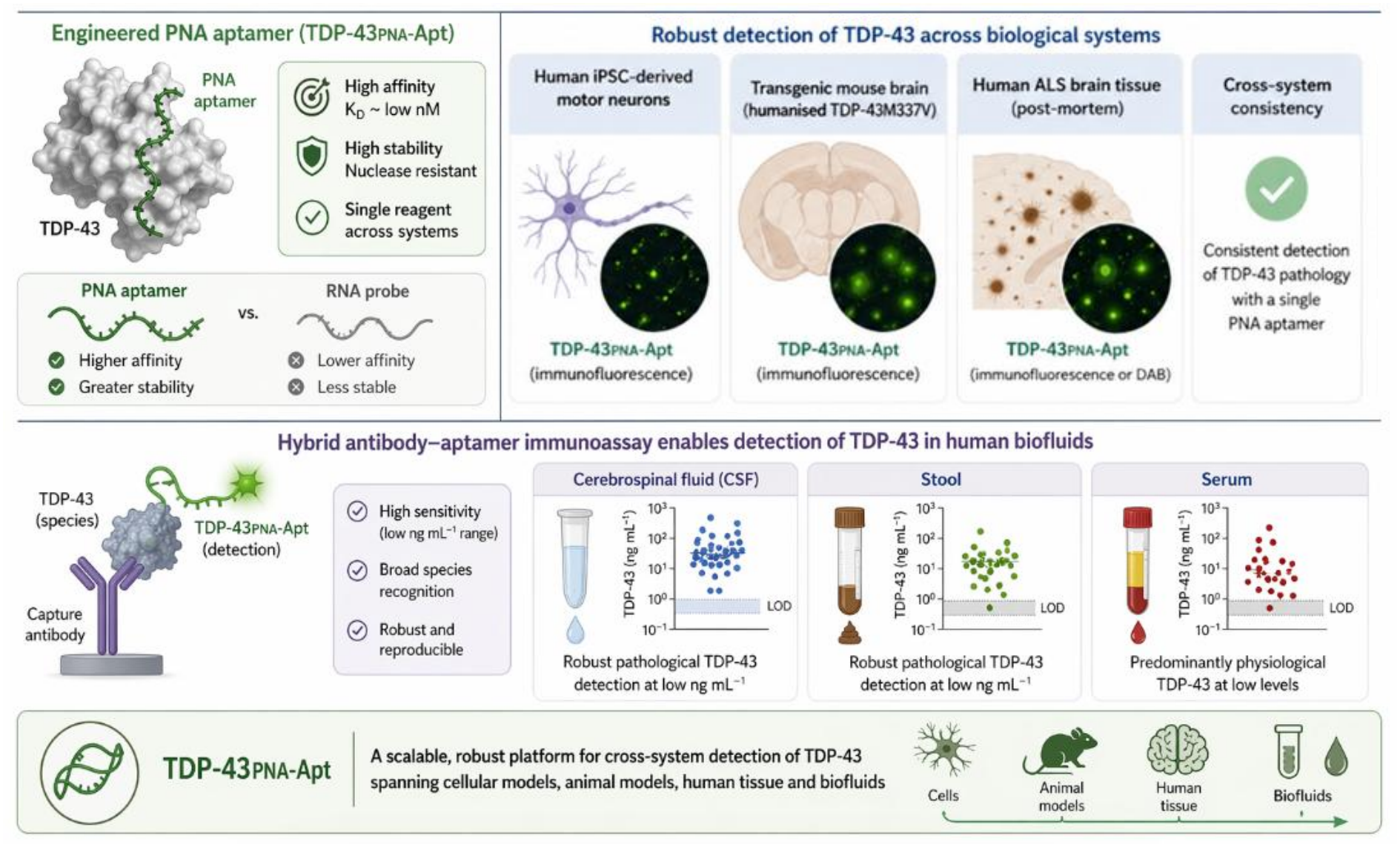

## Introduction

Reliable detection of pathological proteins across experimental systems is a prerequisite for both mechanistic insight and translational progress in neurodegenerative disease research. Transactive response DNA-binding protein 43 (TDP-43) is a defining pathological hallmark in amyotrophic lateral sclerosis, frontotemporal dementia [1], and related disorders [2], yet its robust detection remains technically challenging. Antibody-based approaches, while widely used, suffer from inherent limitations including batch-to-batch variability, finite shelf-life, and sensitivity to conformational and post-translational changes that can obscure epitope accessibility [3]. These issues are particularly pronounced for TDP-43, which is highly prone to epitope masking, necessitating antigen retrieval steps in tissue-based assays and complicating cross-platform reproducibility, with different antibodies suitable for different uses [4]. Such limitations hinder standardisation across laboratories and constrain translational applications that require consistency, scalability, and robustness.

Aptamer-based detection strategies offer an attractive alternative to antibodies, combining high target specificity with chemical definability and reproducible synthesis [5]. RNA aptamers in particular have shown promise as antibody surrogates, including for TDP-43 detection, where improved sensitivity has been reported while maintaining specificity comparable to established antibody reagents [6, 7]. However, RNA aptamers remain vulnerable to nuclease degradation, require careful handling, and can exhibit reduced stability in complex biological environments such as long-term cell culture experiments. An adapted protocol for human tissue staining also requires crosslinking of the RNA aptamer onto the tissue to facilitate target detection, again complicating workflows as this is an additional overnight step [7]. These constraints limit their practical deployment in translational pipelines, where robustness and ease of use are critical.

Peptide nucleic acids (PNAs) represent a further evolution of aptamer technology with distinct advantages for translational research. PNAs possess a neutral peptide-like backbone that confers exceptional resistance to enzymatic degradation, high thermal and chemical stability, and improved cell penetrance relative to RNA aptamers [8]. Unlike RNA, PNAs are resistent to nuclease activity and maintain structural integrity across a broad range of experimental conditions, enabling simplified handling, prolonged storage, and consistent performance. Importantly, PNAs retain the molecular precision and batch reproducibility of synthetic nucleic acid-based reagents, while avoiding many of the variability and stability issues inherent to biological reagents such as antibodies. These properties are consistent with enhanced functional binding and open the possibility for applications beyond *ex vivo* detection, including adaptation as PET tracers or other *in vivo* imaging probes, although such uses were not explored in the present study.

From a translational perspective, these features position PNA-based probes as highly attractive tools for standardised protein detection across diverse experimental contexts, including human induced pluripotent stem cell (hiPSC)-derived systems and human post-mortem tissue. Their stability, chemical definition, and improved cellular uptake support reproducibility across laboratories and time, facilitating longitudinal studies, multi-site validation, and potential clinical assay development. Moreover, the compatibility of PNAs with both chromogenic and fluorescent detection modalities enables seamless integration into existing histological and imaging workflows without extensive protocol modification, while also providing a foundation for future translational applications, such as *in vivo* imaging or targeted diagnostics.

In this study, we build upon our previously developed RNA aptamer for TDP-43 [6, 7] by engineering a high-affinity PNA-based aptamer, optimised for enhanced binding and experimental robustness. We demonstrate its applicability across human hiPSC-derived cultures, mouse and human *post-mortem* tissue and three human biofluid matrices (CSF, serum and stool). Together, this work establishes PNA aptamers as a translationally advantageous alternative to antibodies and RNA aptamers for reliable TDP-43 detection across human cellular and tissue paradigms.

## Methods

### PNA synthesis

Custom Peptide Nucleic Acid (PNA) Synthesis [Ac]CGGUGUUGCU-Lys(ATTO488/biotin)-NH2 1-2 OD, >90% HPLC was manufactured by Bio-Synthesis, Inc, 800 Mario Ct, Lewisville 75057-4127, Tx, United States.

### Tissue and biofluid samples

Human biofluid samples were obtained through the Target ALS consortium under their established ethical governance framework and material transfer agreements. De-identified serum and cerebrospinal fluid (CSF) samples from individuals with ALS and control donors were provided by Target ALS and handled in accordance with the relevant institutional and regulatory approvals.

Human post-mortem brain tissue was obtained from the Edinburgh Brain Bank (ethics approval from East of Scotland Research Ethics Service, (REC: 21/ES/0087, IRAS: 298880)) in line with the Human Tissue (Scotland) Act. Use of human tissue for post-mortem studies has been reviewed and approved by the Edinburgh Brain Bank ethics committee and the Academic and Clinical Central Office for Research and Development (ACCORD) medical research ethics committee (AMREC).

Paraformaldehyde fixed mouse tissue samples were derived from a previously described study of transgenic mice expressing humanised TDP-43 (M337V) from the Rosa26 locus and were collected as part of that experimental protocol [9,10]. All animal procedures were conducted in accordance with institutional guidelines and approved by the relevant regulatory authorities. The use of animals and all procedures were performed according to the guidelines of the Canadian Council on Animal Care and were approved by the CRCHUM animal care committee (CIPA).

Human stool samples were collected prospectively through the NHS Grampian Biorepository under an approved research protocol (NHS Grampian Biorepository under existing ethical frameworks: Research type: Research Tissue Bank; IRAS ID: 296502; REC name: North of Scotland Research Ethics Committee 2; REC reference: 21-NS-0047. Tissue samples were requested from the NHS Grampian Biorepository, under existing ethical frameworks, with a tissue request number of TR301. All participants provided informed consent for sample collection and research use. Samples were processed and stored by the biorepository according to established biospecimen handling procedures prior to analysis.

### hiPSC culture and maintenance

Human induced pluripotent stem cells (hiPSCs) from a healthy female donor (SCTi003-A; 200-0511, STEMCELL Technologies) were thawed and maintained in 6-well plates coated with 80 μg/mL Corning® Matrigel® (Corning, Cat No 354277) in Essential 8 Flex medium kit (Fisher Scientific Cat No A2858501), with daily medium changes and routinely passaged with 0.5mM EDTA (Fisher Scientific Cat No 15575-020). During passaging, larger hiPSC colonies were gently dissociated by pipetting into small cell aggregates of approximately 10 cells before replating. For cryopreservation, hiPSCs were resuspended in Knockout serum Replacement (10828010, Fisher Scientific) with 10% DMSO, placed in a Mr. Frosty freezing container for 24h at −80°C and transferred to liquid nitrogen for long-term storage.

### Generation of neural progenitor cells

Neural progenitor cells (NPCs) were generated according to the differentiation protocol previously described [11]. Briefly, iPSC colonies from 3–5 wells were harvested 2–3 days after seeding, when individual colonies were still relatively small and well separated. Colonies were detached by incubation with collagenase IV (7909, STEMCELL Technologies) for 20 min at 37 °C and 5% CO₂, gently collected and transferred into a T25 flask containing basal differentiation medium supplemented with 40 μM SB431542 (1614, Bio-Techne), 0.2 μM LDN (SML0559, Sigma), 3 μM CHIR (4423, Bio-Techne) and 5 μM Y-27632 (10-2301, Focus Biomolecules).

Basal differentiation medium consisted of DMEM/F-12 and Neurobasal medium at a 1:1 ratio (21103049 and 31330038, Fisher Scientific, respectively), supplemented with 1× N2 (17502048, Fisher Scientific), 1× B27 without vitamin A (12587010, Fisher Scientific), 50 units/ml penicillin–streptomycin, 1× L-glutamine (G7513, Sigma), 0.1% β-mercaptoethanol (31350010, Fisher Scientific) and 0.5 μM ascorbic acid (A4403, Sigma).

The differentiation medium was refreshed on day 1 using the same composition. On days 2 and 4, medium was replaced with basal medium containing 0.1 μM retinoic acid (RA; R2625, Sigma) and 500 nM Smoothened agonist (SAG; 566660, Sigma). From day 7, brain-derived neurotrophic factor (BDNF; 17853363, Fisher Scientific) and glial cell line-derived neurotrophic factor (GDNF; 17874173, Fisher Scientific) were included at 10 ng/ml each, alongside RA and SAG. On day 9, the medium was further supplemented with 10 μM DAPT (2634, Bio-Techne).

On day 10, embryoid bodies were incubated with 0.05% Trypsin-EDTA (11580626, Fisher Scientific) for 10 min and subsequently dissociated into single cells. NPCs were cryopreserved at a density of approximately 2 × 10⁶ cells per vial in KnockOut Serum Replacement (10828010, Fisher Scientific) containing 10% DMSO (15498089, Fisher Scientific). Cryovials were maintained at −80 °C for 24 h in a Mr. Frosty freezing container before being transferred to liquid nitrogen for long-term storage. Each differentiation, initiated from 3–5 wells of iPSCs, typically yielded 20–40 × 10⁶ NPCs.

For TDP-43 PNA-Apt staining experiments, cryopreserved day 10 NPCs were thawed and seeded in 24-well plates at a density of 35,000 cells per well in day 9 differentiation medium supplemented with RevitaCell™ Supplement (1X) (A2644501, Fisher Scientific).

### Sodium arsenite treatment

On day 37, sodium (meta)arsenite (SA; Sigma, catalogue no. S7400) solution was prepared in dH₂O and diluted into culture medium immediately before treatment at a final concentration of 50 µM. SA-containing medium, vehicle control medium (dH₂O diluted in culture medium) plus a non-treated control (fresh culture medium) were added to the wells and maintained in the incubator for 1h.

### TDP-43^PNA-Apt^ staining in cultured adherent cells

Day 37 motor neurons (MNs) were fixed with 4% paraformaldehyde (PFA; 10751395, Fisher Scientific) and incubated for 15 min at room temperature. The fixative was then removed and cells were washed three times with DPBS. Cells were then permeabilised using Protease III (BaseScope™ Reagent Kit, Advanced Cell Diagnostics) diluted 1:15, pre-warmed to 40 °C and applied for 15 min at 40 °C, followed by two washes in DPBS for 2 min each. Cells were subsequently incubated with the TDP-43 PNA aptamer (1:100 dilution from a 78 μM stock solution in H₂O) for 1 h at room temperature. Following incubation, cells were washed twice with H₂O and counterstained with Hoechst 33342 (2 μg/mL; Sigma-Aldrich) for 5 min. Cells were washed twice more with H₂O and mounted on glass slides using Mowiol® 4-88 (81381, Sigma) mounting medium.

### Microscopy of cultured adherent cells

Imaging was performed using a Zeiss LSM 880 Airyscan laser scanning confocal microscope (Microscopy and Histology Core Facility, University of Aberdeen, UK), equipped with a 63×/1.4 NA oil immersion objective. A minimum of 10 cells per well were imaged. Z-stacks were acquired with a minimum of 9 optical sections per stack and a z-step interval of 1.02 µm.

### Cell immunofluorescence image analysis

A random trees (RTrees) classifier was trained on Atto488 channel images using Gaussian, Laplacian of Gaussian, weighted deviation, gradient magnitude, structure tensor max eigenvalue, structure tensor min eigenvalue, structure tensor coherence, Hessian determinant, Hessian max eigenvalue, Hessian middle eigenvalue and Hessian min eigenvalue transformation features. This classifier was trained based on annotations from two ROIs condition (6 images) and was applied to the whole dataset 68-74 cells per condition (49 images; Control n=68 cells; H_2_O control n=71 cells, sodium arsenite Treated n=74 cells) to output the number of detections, as well as area, length, minimum diameter, maximum diameter, circularity and solidity of detections. Using a classifier with input from multiple features, rather than raw intensity allows for correction for autofluorescence differences and other artifacts in an objective manner. Number of detections was normalised to number of cells per image. Shape features of detections were averaged (mean) across each image. Kruskall-wallis test with pairwise wilcox post-hoc testing was used to evaluate differences in detection features between groups.

### TDP-43^PNA-Apt^ staining in mouse and human post-mortem tissue

Paraffin-embedded human tissue sections were deparaffinised with two 3-min xylene washes, followed by two 2-min ethanol washes, and rehydrated in water for 5 min. OCT embedded mouse tissue did not require this step. Antigen retrieval was performed in 10 mM citric acid buffer (pH 6) using a pressure cooker for 15 min. Endogenous peroxidase activity was blocked using 3% H₂O₂ (Leica Novolink polymer detection kit) for 30 min, followed by washing in TBS. Avidin and biotin blocking steps were performed using the Abcam Avidin/Biotin Blocking Kit (ab64212). Sections were incubated with avidin block for 15 min, washed in TBS for 5 min, then incubated with biotin block for 15 min. Sections were washed in dH₂O for 5 min before incubation with TDP-43^PNA-Apt^ for 1 h at room temperature.

For chromogenic IHC, following TDP-43^PNA-Apt^ incubation, sections were washed in dH₂O (5 min), incubated with anti-biotin/HRP (1:100 in dH₂O) for 30 min, washed again in dH₂O (5 min), and developed using DAB solution (50 μL chromogen in 1 mL DAB substrate buffer) for 5 min. Sections were thoroughly washed in running water, counterstained with haematoxylin (2 min) and lithium carbonate (30 s), then dehydrated in an ascending ethanol series, cleared in xylene and mounted using standard protocols.

For immunofluorescence staining, paraffin-embedded sections were deparaffinised (OCT embedded mouse tissue did not require this step) and subjected to antigen retrieval as described above. Sections were incubated for 1 h at room temperature in the dark with Atto488-conjugated TDP-43^PNA-Apt^, extensively washed in running water, and mounted using Vectashield with DAPI.

### Mouse immunofluorescence image analysis

A random trees (RTrees) classifier was trained on Atto488 channel images using Gaussian, Laplacian of Gaussian, weighted deviation, gradient magnitude, structure tensor max eigenvalue, structure tensor min eigenvalue, structure tensor coherence, Hessian determinant, Hessian max eigenvalue, Hessian middle eigenvalue and Hessian min eigenvalue transformation features. This classifier was trained based on annotations from one ROI per mouse (14 images)and was applied to the whole dataset three ROIs per mouse (42 images) to output the number of detections, area of detections and intensity of detections. Using a classifier with input from multiple features, rather than raw intensity allows for correction for autofluorescence differences and other artifacts in an objective manner. Minimum detection size inputted into the classifier was 4 pixels and we used a local mean subtraction for local normalisation. For each individual mouse, a product score (PScore) was calculated from the products of “Area” (mean area from 3 ROIs) x Number of detections (sum of detection number from 3 ROIs) x Intensity (mean DAB staining intensity from 3 ROIs).

### TDP-43 PNA-aptamer ELISA adaptation for detection of TDP-43 in biofluids

Total TDP-43 concentrations were measured using a commercially available sandwich ELISA kit (Creative Diagnostics, Cat. No. DEIA-BJ758) according to the manufacturer’s protocol. The standard assay was performed as described in the manufacturer’s instructions with minor modifications as outlined below. All samples were analysed in parallel using both the standard antibody-based detection method and a modified PNA aptamer-based detection assay.

For sample loading, 50 μL of undiluted sample was added to each test well for stool and plasma matrices. For CSF, samples were diluted 1:4 in sample dilution buffer and 50 μL of this diluted sample was added to each well. For the detection of total TDP-43 (predominantly physiological non-pathological TDP-43) using the standard assay, the biotin-labelled detection antibody provided in the kit was used according to the manufacturer’s instructions. Briefly, 500 μL of biotin-labelled antibody working solution was added to each well (standards, samples, and blanks), ensuring the solution was dispensed at the bottom of the well without contacting the sidewall. Plates were covered and incubated at 37 °C for 60 min.

For PNA-based detection of pathological TDP-43 species, the biotin-labelled antibody step was replaced with a biotinylated PNA aptamer (3′ biotin tag). In this adapted assay, 50 μL of biotin-labelled PNA aptamer solution (78 μM) was added to each well (standards, samples, and blanks) under the same incubation conditions (37 °C for 60 min). All subsequent steps, including washing, streptavidin-HRP incubation, substrate development, and absorbance measurement, were performed according to the manufacturer’s protocol.

Standard curves were generated according to the kit instructions (R^2^ values were always >0.99 as per the manufacturer’s guidelines), and TDP-43 concentrations were calculated in ng/mL.

Samples were analysed using both the antibody-based and PNA aptamer–based detection methods to enable comparison of total and pathological PNA-derived TDP-43 measurements.

## Results

### Adaptation of a TDP-43 RNA aptamer to a high-affinity PNA backbone improves probe stability and translational utility

To improve the stability and translational applicability of our previously described RNA aptamer targeting TDP-43 [6, 7], we engineered a peptide nucleic acid (PNA)-based analogue. This modification replaces the negatively charged ribose-phosphate backbone of RNA with a neutral, peptide-like backbone, fundamentally altering the electrostatic basis of target engagement (**Figure 1A)**. The RNA-recognition motifs (RRMs) of TDP-43 are the target binding regions for this aptamer sequence. Binding of RNA to the RRM of TDP-43 requires a negatively charged RNA backbone to favourably bind to the positively charged RRM domain. This electrostatic attraction is crucial for functional binding. As illustrated in **Figure 1B**, the RNA aptamer is predicted to bind favourably to monomeric TDP-43 through electrostatic interactions with the positively charged RRMs. In experimental settings, however, efficient aptamer binding is expected to depend on accessibility of the RRM, as endogenous RNA molecules occupying this site may sterically or competitively limit aptamer engagement unless the aptamer exhibits sufficiently high relative affinity. Consequently, under post-fixation conditions, the aptamer is predicted to preferentially label TDP-43 species in which the RRM is unoccupied or aberrantly accessible, thereby conferring relative selectivity for pathologically altered molecules over normally functioning monomeric TDP-43. In conditions where fixation cannot be carried out, for example for live cell imaging or for cell sorting, the RNA aptamer will compete off other RNA molecules and bind to monomer, compromising its specificity. The RNA aptamer can also associate with oligomeric and non-phosphorylated aggregate species that present mixed surface charge, albeit primarily via positively charged regions. In contrast, hyperphosphorylated TDP-43 aggregates, which are predominantly highly negatively charged, are predicted to be poorly recognised by the RNA aptamer due to electrostatic repulsion. Indeed, poor co-localisation of pTDP-43 antibody staining with TDP-43 RNA aptamer staining, compared to excellent co-localisation of C-terminal TDP-43 antibodies with the RNA aptamer has been shown previously [7].

**Figure 1.**
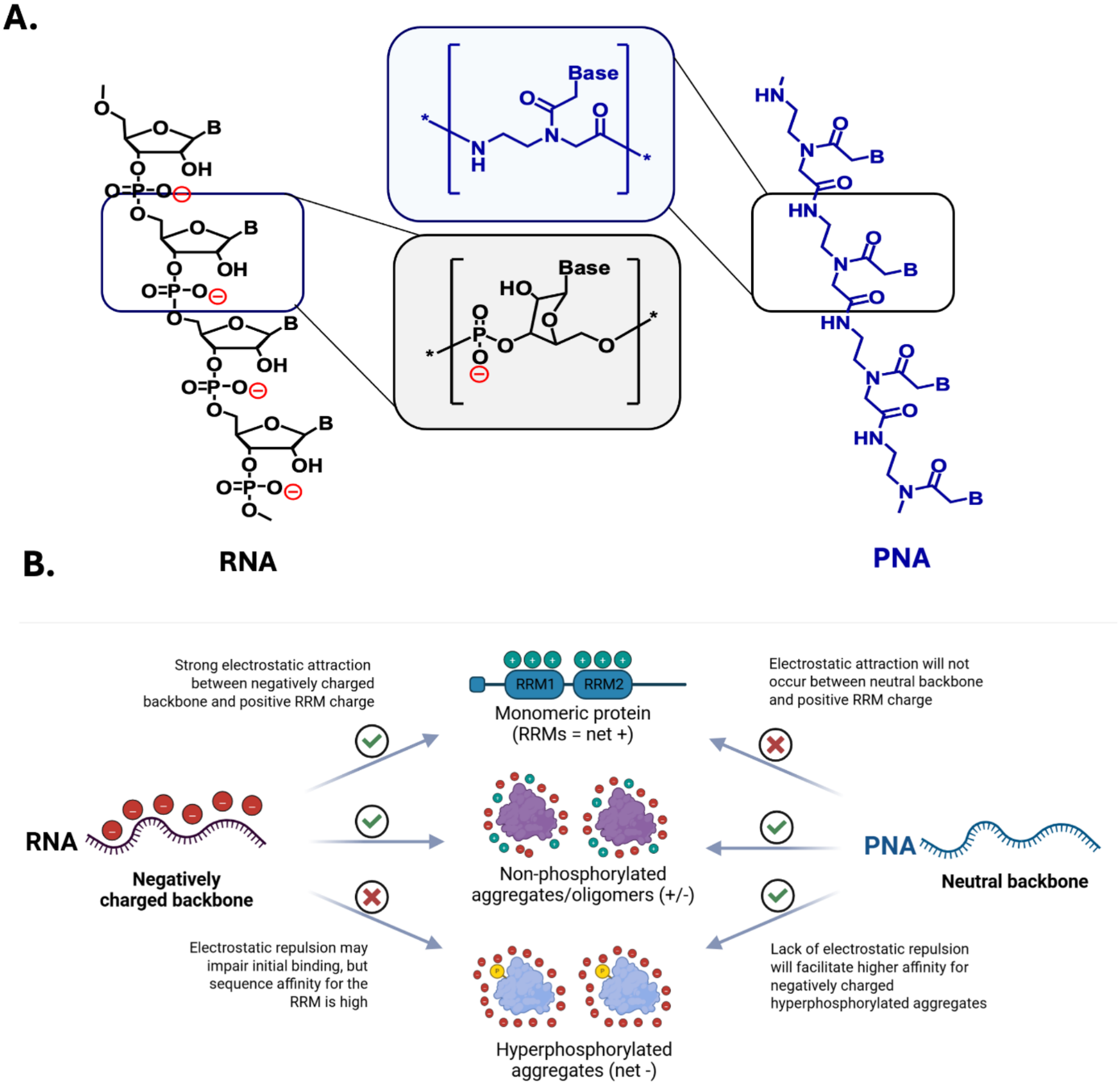
Adaptation of a TDP-43 RNA aptamer to a high-affinity PNA backbone improves probe stability and translational utility. **(A)** Diagram illustrating structural differences between PNA and RNA backbones used for aptamer molecules resulting in different properties notably, neutral and negatively charged backbones respectively. **(B)** Schematic illustration of charge-dependent binding differences between the RNA and PNA aptamers across distinct TDP-43 species. The negatively charged RNA backbone promotes favourable electrostatic interactions with the positively charged RNA-recognition motifs (RRMs) of monomeric TDP-43, theoretically enabling monomer binding. RNA aptamers can also interact with oligomeric and non-phosphorylated aggregate species that display mixed surface charge, but binding would theoretically be restricted to positively charged regions. In contrast, RNA aptamers would have minimal binding to hyperphosphorylated TDP-43 aggregates, which are predominantly negatively charged. The neutral PNA backbone abolishes binding to monomeric TDP-43, where initial interaction is dependent on electrostatic attraction, but enables broader and more favourable binding to aggregated species. PNA probes interact with mixed-charge oligomers and non-phosphorylated aggregates and bind strongly to negatively charged hyperphosphorylated aggregates, resulting in improved specificity for pathological TDP-43 species over physiological monomers.

Conversion to a neutral PNA backbone is predicted to reduce binding to monomeric TDP-43, where interaction is thought to depend substantially on backbone-mediated electrostatic attraction, thereby limiting recognition of physiological monomeric species. In contrast, the PNA probe is predicted to retain binding to oligomeric and non-phosphorylated TDP-43 aggregates and to enable favourable interactions with highly negatively charged hyperphosphorylated aggregates that are less accessible to the RNA aptamer. This preferential recognition of aggregated species may additionally reflect avidity effects arising from the increased density of exposed binding interfaces within multimeric TDP-43 assemblies. In addition to these altered binding properties, the PNA backbone confers resistance to nuclease degradation and enhanced chemical stability while preserving sequence-specific recognition. Together, these features support the PNA aptamer as a more selective and robust probe for pathological TDP-43 species across cellular and tissue-based experimental workflows.

#### Detection and morphological characterisation of TDP-43 cytoplasmic inclusions in sodium arsenite-stressed human iPSC-derived motor neurons

To establish whether the TDP-43 PNA-aptamer detection approach could identify stress-induced TDP-43 pathology in human iPSC-derived motor neurons, cells were exposed to sodium arsenite (SA), an established cellular stressor. In untreated and sham (H₂O)-treated motor neurons, TDP-43 signal was predominantly diffuse, with few discrete cytoplasmic structures detected. In contrast, SA-treated motor neurons exhibited prominent cytoplasmic TDP-43-positive inclusions, readily identifiable across optical sections of the Z-stack (**Figure 2A&B**). To enable objective quantification, images were processed using a trained pixel classifier to generate digital masks identifying individual TDP-43-positive detections. This approach enabled segmentation of discrete structures against the surrounding cellular signal and facilitated quantitative comparison between experimental conditions. Quantification demonstrated an increase in the normalised number of TDP-43-positive detections following SA treatment compared with untreated and sham-treated controls. This difference was statistically significant (Kruskal–Wallis p = 0.01092; untreated versus sham, p = 1.0; untreated versus SA-treated, p = 0.011; **Figure 2C**), supporting the ability of the PNA-aptamer approach to detect stress-associated changes in cytoplasmic TDP-43 pathology.

**Figure 2.**
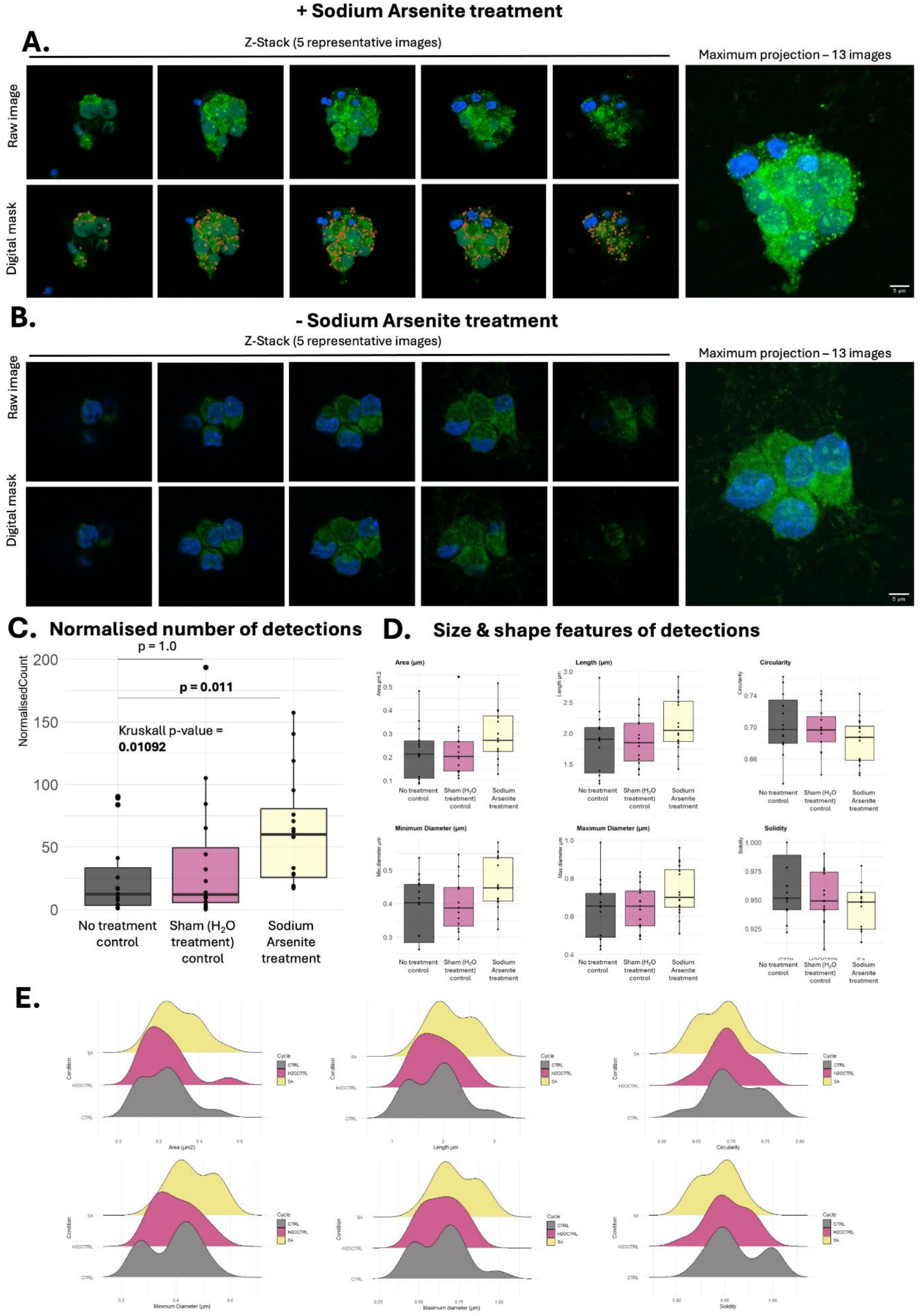
Detection and morphological characterisation of TDP-43 cytoplasmic inclusions in sodium arsenite-stressed human iPSC-derived motor neurons. **(A)** Representative immunofluorescence images of human iPSC-derived motor neurons following sodium arsenite (SA) treatment, demonstrating cytoplasmic TDP-43 inclusions detected using a TDP-43-specific PNA aptamer conjugated to a 3′ Atto488 fluorophore. Five representative optical sections from the Z-stack are shown (upper panel, raw images), alongside the corresponding digital segmentation masks (lower panel). Masks were generated using a trained pixel classifier to identify and segment individual TDP-43-positive inclusions. The right-hand panel shows a maximum-intensity projection of 13 optical sections from the z-stack, illustrating the distribution of cytoplasmic inclusions throughout the cell. **(B)** Representative images from corresponding non-sodium arsenite-treated motor neuron controls, showing the absence of prominent cytoplasmic TDP-43 inclusions. Raw images (upper panel) and corresponding digital segmentation masks (lower panel) are shown, alongside a maximum-intensity projection of 13 optical sections. **(C)** Quantification of the normalised number of TDP-43-positive detections across untreated, sham (H₂O)-treated, and sodium arsenite-treated conditions. Sodium arsenite treatment resulted in an increased number of detected TDP-43-positive inclusions compared with both control conditions. Statistical significance was assessed using a Kruskal–Wallis test (p = 0.01092), with pairwise comparisons indicating no significant difference between untreated and sham-treated controls (p = 1.0), but a significant difference between untreated controls and sodium arsenite-treated cells (p = 0.011). **(D)** Morphological characterisation of individual TDP-43-positive detections across the three experimental conditions, including area (µm²), length (µm), circularity, minimum diameter (µm), maximum diameter (µm) and solidity. These parameters provide a quantitative assessment of inclusion size, geometry and structural complexity, enabling comparison of the morphological characteristics of detected TDP-43-positive structures following sodium arsenite exposure. **(E)** Distribution of morphological features of individual TDP-43-positive detections across untreated (CTRL), sham (H₂OCTRL) and sodium arsenite (SA)-treated conditions. Density plots illustrate the distributions of inclusion area (µm²), length (µm), circularity, minimum diameter (µm), maximum diameter (µm) and solidity. SA treatment was associated with a shift towards larger detection areas, lengths and diameters, whereas circularity and solidity showed overlapping but distinct distribution profiles across conditions. Experiments were performed across three independent differentiations, with three technical replicates. Scale bars, 5 µm. Boxplots show the distribution of measurements, with individual data points representing detected structures.

We next examined the morphological characteristics of individual TDP-43-positive detections to determine whether SA exposure was associated with changes in inclusion morphology (**Figure 2D**). Quantitative assessment included inclusion area, length, minimum and maximum diameter, circularity and solidity. SA-treated cells showed a tendency towards larger detections, with increased area, length and diameter measurements, alongside reduced circularity and solidity. These morphological features suggest that SA-induced TDP-43-positive structures differ not only in abundance but also in their physical characteristics, consistent with the formation of larger and more morphologically complex cytoplasmic structures (**Figure 2D**). To further investigate these morphological differences, we examined the distribution of individual detection measurements across experimental conditions using density plots (**Figure 2E**). This demonstrated a clear shift towards larger structures following SA treatment, with rightward shifts in the distributions of inclusion area, length, minimum diameter and maximum diameter compared with untreated and sham-treated controls. These distributions also highlighted the heterogeneity of detected structures within each condition, with evidence of multiple distribution peaks for some morphological parameters. In contrast, circularity and solidity exhibited overlapping distributions between conditions, although differences in their distribution profiles were apparent. Together, these analyses demonstrate that sodium arsenite exposure in human iPSC-derived motor neurons is associated with an increase in the abundance of TDP-43-positive detections and a shift towards larger pathological structures, providing complementary quantitative and distribution-based characterisation of stress-associated TDP-43 pathology.

#### Fixation-independent detection of TDP-43 pathology in mouse and human tissue using a PNA aptamer

Using a mouse model expressing human mutant TDP-43 (M337V), and exposed to environmental heat stress, as published previously [9], we wanted to establish if the PNA aptamer could be used to distinguish TDP-43 aggregates in tissue from preclinical models. We show that PNA-labelled aggregates can be reliably detected and quantified in cortical mouse brain tissue, enabling downstream morphological feature extraction and aggregate scoring (**Figure 3A**). Detection characteristics were measured using three parameters (detection number, size of detection, and intensity) combined into a product score (Pscore). A two-factor Gaussian linear model (equivalent to a two-way ANOVA) was used to examine the effects of Genotype, Condition, and their interaction on Pscore (model <-lm(Pscore ∼ Genotype * Condition) (**Figure 3B**). Prior to modelling, exploratory raw data inspection and assumption testing were performed. Histograms and Q–Q plots were generated for each Genotype × Condition group to visually assess distributional properties and normality. Shapiro–Wilk tests indicated no significant deviations from normality within any group (M337V Control: W=0.964, p=0.802; M337V Stress: W=0.939, p=0.647; NTg Control: W=0.980, p=0.726; NTg Stress: W=0.852, p=0.247). Homogeneity of variance was assessed using median-centred Levene’s tests, which confirmed equal variances across groups (F_3,10_=0.5, p=0.683). Group-level skewness values ranged from 0.30–0.66, indicating only mild skew, while kurtosis values ranged from 1.50–1.98, suggesting only minor departures from Gaussian distributions without evidence of heavy tails. No statistical outliers were detected in any group.

**Figure 3.**
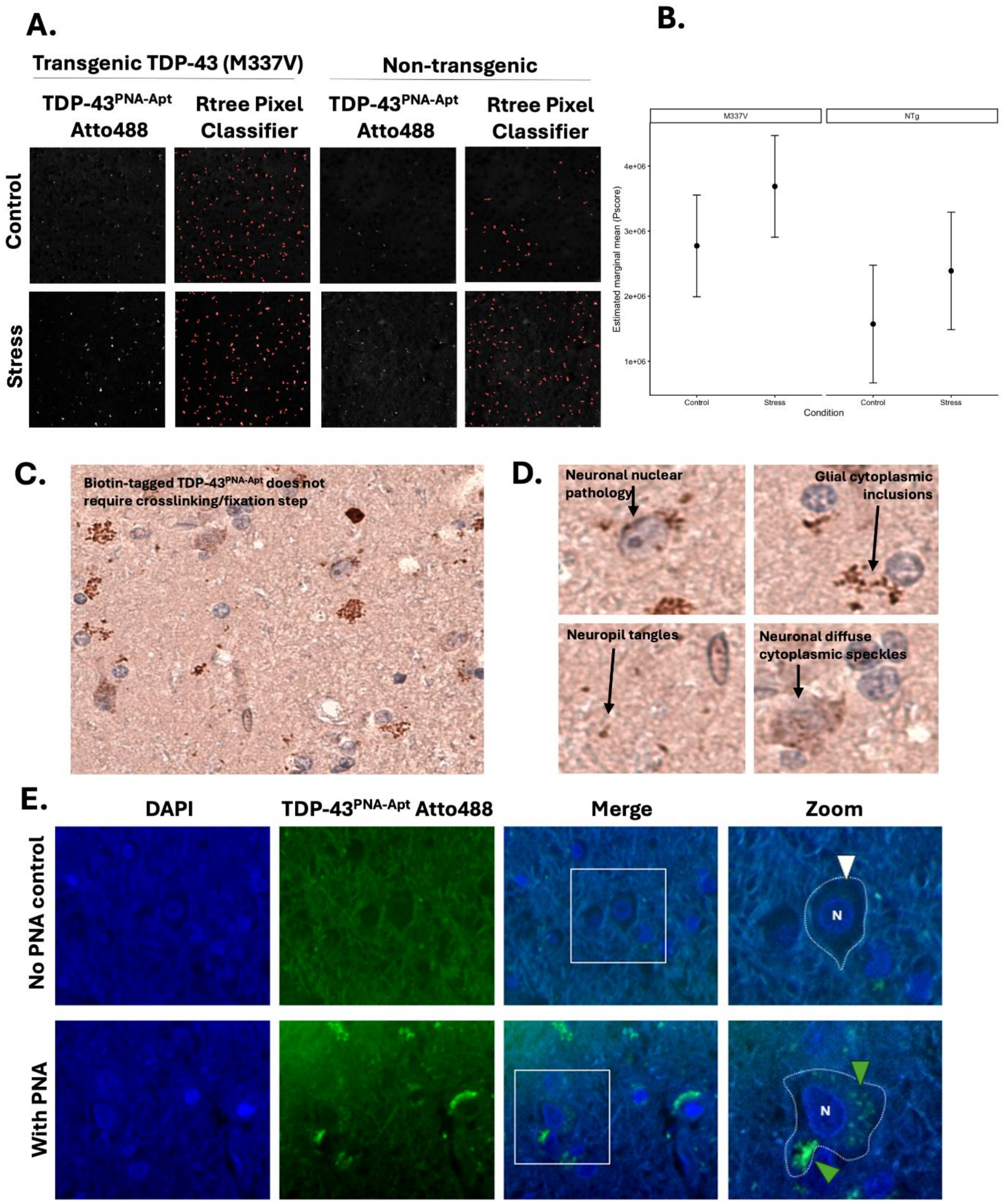
Fixation-independent detection of TDP-43 pathology in mouse and human tissue using a PNA aptamer. **(A)** Representative fluorescence microscopy images of TDP-43 aggregates in layer 5 of the motor cortex labelled with a PNA aptamer conjugated to Alexa Fluor 488. The left panel shows the raw grayscale fluorescence image of tissue sections, while the right panel shows the corresponding aggregates identified using an R-tree-based classification algorithm. This automated segmentation approach enables robust detection of aggregate structures, from which three morphological detection descriptors were extracted and integrated into a composite product score (Pscore). **(B)** Estimated marginal means (EMMs) of Pscore derived from a linear model including Genotype, Condition, and their interaction (Pscore ∼ Genotype × Condition). Points represent model-adjusted means for each Condition within each Genotype (M337V and NTg), with error bars indicating 95% confidence intervals. No significant Genotype × Condition interaction was detected (p = 0.901), indicating that the effect of Condition does not differ between genotypes. A significant main effect of Genotype (p = 0.008) and Condition (p = 0.042) was observed overall. Although EMMs suggested higher Pscore under Stress in both genotypes, post hoc pairwise comparisons (Holm-adjusted) between Control and Stress within each Genotype were not statistically significant (all p > 0.05). The lack of significant within-genotype pairwise differences after correction for multiple comparisons may reflect limited statistical power and the conservative nature of multiplicity adjustment, which reduces the likelihood of detecting modest effects in small sample datasets. **(C)** Detection of TDP-43 pathology in human post-mortem motor cortex from an individual with ALS using a biotinylated TDP-43^PNA-Apt^ and chromogenic (DAB) staining. Robust signal is observed without paraformaldehyde fixation, highlighting the higher affinity of the PNA probe and its compatibility with fixation-free workflows, in contrast to the RNA aptamer. Scale bars, 50 μm. **(D)** Higher-magnification views of regions indicated in (D), revealing neuronal nuclear and cytoplasmic inclusions, glial cytoplasmic inclusions, neuropil tangles, and diffuse neuronal cytoplasmic speckling. **(E)** Immunofluorescence images from the same post-mortem case, confirming TDP-43 pathology and demonstrating compatibility of the 3’ Atto488 tagged PNA probe with fluorescent detection modalities in tissue as well as cell culture.

Residual diagnostics from the fitted model further supported model assumptions, with residuals showing no significant deviation from normality assessed by Shapiro–Wilk test (W=0.940, p=0.413), and visual inspection of residual Q–Q plots indicating acceptable normality. Together, these diagnostics supported the suitability of Gaussian linear modelling for the data. The fitted model (Pscore ∼ Genotype * Condition) was statistically significant overall (F_3,10_=5.44, p=0.0177), explaining approximately 62% of the variance in Pscore (R^2^=0.620; adjusted R^2^=0.506). Two-way ANOVA revealed a significant main effect of Genotype (F_1,10_=10.88, p=0.008), indicating that Pscore differed significantly between genotypes. A significant main effect of Condition was also observed (F_1,10_=5.41, p=0.042), demonstrating that stress exposure significantly altered Pscore overall. In contrast, the Genotype × Condition interaction was not significant (F_1,10_=0.016, p=0.901), indicating that the effect of stress was similar across genotypes.

Estimated marginal means showed that, within the M337V group, Pscore increased from 2.77 x 10^6^ (95% CIs; 1.99 −3.56 x 10^6^) under Control conditions to 3.69 x 10^6^ (95% CIs; 2.91-4.47 x 10^6^) under Stress conditions. In the NTg group, Pscore increased from 1.57 x 10^6^ (95% CIs; 0.67 −2.47 x 10^6^) to 2.39 x 10^6^ (95% CIs; 1.49 −3.29 x 10^6^) following Stress exposure. Pairwise comparisons were performed using estimated marginal means (EMMs) derived from the fitted two-way linear model (using the emmeans R package to apply appropriate model-based contrasts and post hoc comparisons). Specifically, Control versus Stress contrasts were tested separately within each genotype using pairwise comparisons of EMMs, with Holm-adjusted p-values used to correct for multiple comparisons. Pairwise comparisons with Holm correction showed that the Control versus Stress contrast did not reach statistical significance within either genotype (M337V: p=0.095; NTg: p=0.184), although both groups showed a consistent directional increase under Stress conditions. Genotype comparisons within each Condition demonstrated that M337V animals exhibited significantly higher TDP-43 aggregates burden (Pscore values) than non-transgenic (NTg) animals under both *Control* conditions (p=0.0488) and *Stress* conditions (p=0.036) (**Figure 3B**). Collectively, these findings indicate that Genotype is the primary determinant of Pscore differences, while Stress exerts an additive effect that is broadly consistent across genotypes. Consistent with the absence of an interaction effect, genotype-specific pairwise comparisons of Control versus Stress conditions did not individually reach statistical significance following multiple-comparison correction, despite both genotypes showing similar directional increases under Stress conditions. This likely reflects reduced statistical power in the post hoc comparisons due to the relatively small sample size here and subsequent increased uncertainty in the estimates, particularly after adjustment for multiple testing, which controls the family-wise error rate but can be conservative in low-powered designs. In this context, the absence of significant pairwise effects does not necessarily indicate a true lack of within-genotype differences, but rather that the observed effect sizes were insufficiently precise to meet the stricter significance threshold after correction.

To evaluate the performance of the PNA aptamer in human tissue, we examined *post-mortem* motor cortex from an individual with ALS using both chromogenic and fluorescent detection approaches. Pathological TDP-43 was readily detected using a biotinylated PNA aptamer with DAB chromogenic staining, revealing a robust signal in the absence of paraformaldehyde fixation (**Figure 3C**). This contrasts with RNA aptamer–based protocols, which require overnight fixation (either with UV light or PFA) post incubation with aptamer to stabilise target engagement, and indicates enhanced binding affinity of the PNA probe for aggregated TDP-43 species *in situ*.

Higher-magnification analysis revealed characteristic TDP-43 pathological features, including neuronal nuclear and cytoplasmic inclusions, glial cytoplasmic inclusions, neuropil tangles, and diffuse neuronal cytoplasmic speckling (**Figure 3D**). Consistent pathology was also detected using a fluorescently conjugated PNA aptamer (3′ Atto488) in the same case, demonstrating compatibility with immunofluorescence-based imaging in *post-mortem* tissue as well as in cell culture models (**Figure 3E**). Together, these findings demonstrate that the PNA aptamer enables sensitive and fixation-independent detection of pathological TDP-43 across multiple histological modalities, supporting its versatility for both standard and fluorescence-based tissue analyses.

#### Hybrid antibody-PNA ELISA enables detection of physiological and pathological TDP-43 in ALS biofluids

To assess whether the PNA aptamer could support quantitative detection of TDP-43 species in human biofluids, we adapted a commercial sandwich ELISA to incorporate aptamer-based detection. In the standard assay configuration, capture and detection are mediated by antibodies to quantify total TDP-43 (i.e. not specific to the aggregated/pathological form). In the modified configuration, the capture antibody was retained, but the detection antibody was replaced with a biotinylated PNA aptamer, enabling detection of pathological TDP-43 species recognised by the PNA aptamer (**Figure 4A**).

Using this hybrid antibody-PNA ELISA, we first analysed cerebrospinal fluid (CSF) samples from individuals with ALS and control donors (**Table 1**). Detection of PNA-reactive TDP-43 species was significantly more frequent in ALS samples compared with controls (Fisher’s exact test, *p* = 0.0281; **Figure 4B**). Quantification of aptamer-detected TDP-43 revealed higher concentrations in ALS CSF relative to controls, with several samples below the assay limit of detection (0.18 ng/mL) (Mann–Whitney U test, *p* = 0.0396; **Figure 4C**).

**Table 1.** Clinical and demographic characteristics of study participants whose cerebrospinal fluid (CSF) samples were analysed by ELISA. The table summarises participant demographics, clinical variables, and ELISA-derived concentrations of total TDP-43 and pathological TDP-43 measured in CSF samples. Abbreviations: CSF, cerebrospinal fluid; ELISA, enzyme-linked immunosorbent assay; TDP-43, TAR DNA-binding protein 43kDa.

| **Sample ID** | **Disease status** | **Sex** | **ALS Diagnosis Revised El Escorial** | **Site Of Motor Onset** | **ALSFRS** | **Antibody TDP-43 (total TDP-43)** | **PNA-APT TDP-43 (pathological)** |
|---|---|---|---|---|---|---|---|
| 1 | ALS | Male | Definite ALS | Limb | 39 | <LOD | 0.783719928 |
| 2 | ALS | Female | Definite ALS | Limb | 28 | <LOD | <LOD |
| 3 | ALS | Male | Definite ALS | Limb | 21 | <LOD | 0.517192728 |
| 4 | ALS | Male | Definite ALS | Limb | 23 | <LOD | <LOD |
| 5 | ALS | Male | Definite ALS | Limb | 30 | <LOD | 0.658295501 |
| 6 | ALS | Male | Definite ALS | Limb | 34 | <LOD | 1.653853496 |
| 7 | ALS | Male | Possible ALS | Limb | 23 | <LOD | <LOD |
| 8 | ALS | Male | Probable ALS - Lab Supported | Bulbar | 43 | <LOD | 0.740605646 |
| 9 | ALS | Female | Probable ALS - Lab Supported | Limb | 46 | <LOD | 2.441676919 |
| 10 | ALS | Male | Probable ALS - Lab Supported | Limb | Not done | <LOD | <LOD |
| 11 | C9 carrier | Male | N/A | N/A | N/A | <LOD | <LOD |
| 12 | C9 carrier | Female | N/A | N/A | N/A | <LOD | 0.756283407 |
| 13 | Control | Female | N/A | N/A | N/A | <LOD | <LOD |
| 14 | Control | Female | N/A | N/A | N/A | <LOD | <LOD |
| 15 | Control | Male | N/A | N/A | N/A | <LOD | <LOD |
| 16 | Control | Male | N/A | N/A | N/A | <LOD | <LOD |
| 17 | Control | Female | N/A | N/A | N/A | <LOD | <LOD |
| 18 | Control | Female | N/A | N/A | N/A | <LOD | <LOD |
| 19 | Control | Female | N/A | N/A | N/A | <LOD | 1.226625592 |
| 20 | Control | Female | N/A | N/A | N/A | <LOD | <LOD |

We next examined serum samples using the same approach (**Table 2**). In contrast to CSF, serum samples contained only total TDP-43 (predominantly physiological non-pathological TDP-43) detected by the conventional antibody-antibody ELISA configuration, with undetectable PNA-reactive species in both ALS and control samples (**Figure 4D,E**). There was no difference between ALS and control in terms of the number of cases with evidence of TDP-43 signal (**Figure 4D**) or absolute values (**Figure 4E**). Previous reports of slightly lower levels on TDP-43 in the serum from cases were also observed in our data, although the difference was not statistically significant.

**Table 2.** Clinical and demographic characteristics of study participants whose serum samples were analysed by ELISA. The table summarises participant demographics, clinical variables, and ELISA-derived concentrations of total TDP-43 and pathological TDP-43 measured in serum samples. Abbreviations: ELISA, enzyme-linked immunosorbent assay; TDP-43, TAR DNA-binding protein 43kDa.

| **Sample ID** | **Disease status** | **Sex** | **ALS Diagnosis Revised El Escorial** | **Site Of Motor Onset** | **ALSFRS** | **Antibody TDP-43 (total TDP-43)** | **PNA-APT TDP-43 (pathological)** |
|---|---|---|---|---|---|---|---|
| 21 | ALS | Male | Definite ALS | Limb | 34 | 0.701548006 | <LOD |
| 22 | ALS | Male | Probable ALS | Limb | 36 | 2.726959939 | <LOD |
| 23 | ALS | Male | Probable ALS | Limb | 42 | 3.863620706 | <LOD |
| 24 | ALS | Male | Probable ALS - Lab Supported | Limb | 39 | 1.767657679 | <LOD |
| 25 | ALS | Male | Probable ALS - Lab Supported | Limb | 31 | <LOD | <LOD |
| 26 | ALS | Male | Probable ALS - Lab Supported | Limb | 45 | 0.630016869 | <LOD |
| 27 | ALS | Male | Probable ALS - Lab Supported | Bulbar | 41 | 2.977809376 | <LOD |
| 28 | ALS | Female | Probable ALS - Lab Supported | Limb | 27 | 0.209648388 | <LOD |
| 29 | ALS | Female | Probable ALS - Lab Supported | Limb | 28 | 0.5036124 | <LOD |
| 30 | ALS | Female | Probable ALS - Lab Supported | Limb | 45 | 2.065540985 | <LOD |
| 31 | Control | Male | N/A | N/A | N/A | <LOD | <LOD |
| 32 | Control | Female | N/A | N/A | N/A | 0.368388861 | <LOD |
| 33 | Control | Female | N/A | N/A | N/A | 1.490351471 | <LOD |
| 34 | Control | Male | N/A | N/A | N/A | 2.600555469 | <LOD |
| 35 | Control | Male | N/A | N/A | N/A | 7.059989348 | <LOD |
| 36 | Control | Female | N/A | N/A | N/A | 2.250738374 | <LOD |
| 37 | Control | Female | N/A | N/A | N/A | 8.049668256 | <LOD |
| 38 | Control | Female | N/A | N/A | N/A | 2.322269511 | <LOD |
| 39 | Control | Male | N/A | N/A | N/A | 0.242964288 | <LOD |

**Figure 4.**
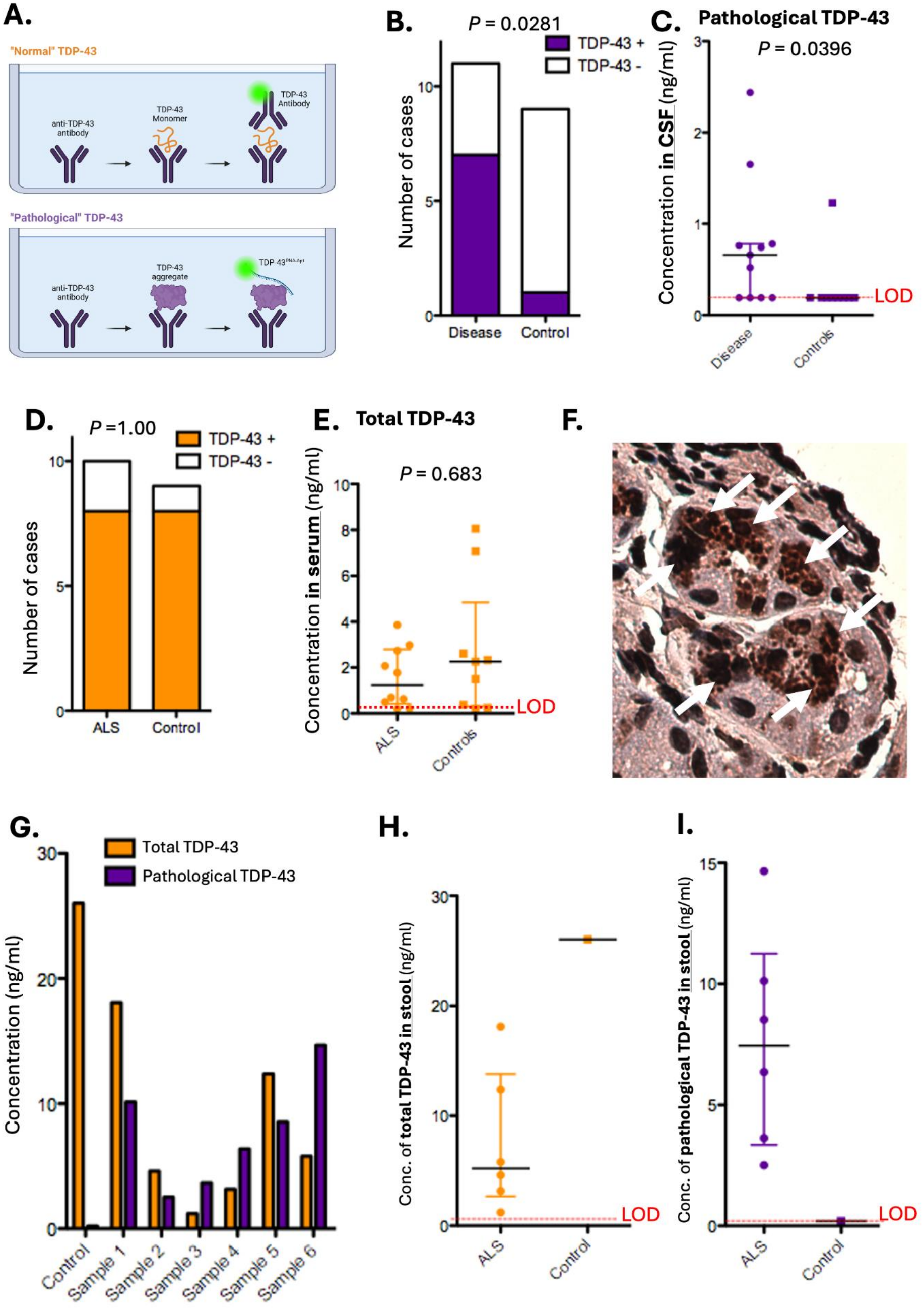
Hybrid antibody-PNA ELISA enables detection of total and pathological TDP-43 in ALS biofluids. **(A)** Schematic of the ELISA configurations used in this study. The upper schematic illustrates the standard sandwich ELISA used to detect total TDP-43, employing antibody capture and antibody-based detection. The lower schematic shows the modified assay configuration in which the detection antibody is replaced with a biotinylated PNA aptamer. Total TDP-43 detected by antibody-antibody ELISA is represented in orange, whereas aptamer-detected TDP-43 species are shown in purple. **(B)** Proportion of CSF samples with detectable PNA-reactive TDP-43 in ALS and control groups. CSF samples contained only pathological TDP-43 (no total TDP-43). Purple indicates samples positive for PNA-detected TDP-43 and white indicates negative samples (Fisher’s exact test, *p* = 0.0281). **(C)** Concentrations of PNA-detected TDP-43 in CSF samples from ALS and control donors. Red dashed line indicates the assay limit of detection (0.21 ng/mL). Statistical significance was assessed using a Mann-Whitney *U* test (*p* = 0.0396). **(D,E)** Analysis of serum samples using the hybrid ELISA platform. Serum samples contained only total TDP-43 detected by the antibody-antibody ELISA configuration, with no PNA-reactive TDP-43 detected. **(D)** Proportion of serum samples with detectable total TDP-43 in ALS and control groups. Serum samples contained only total TDP-43 (no pathological TDP-43). Orange indicates samples positive for antibody-detected TDP-43 and white indicates negative samples (Fisher’s exact test, *p* = 1.0). **(E)** Concentrations of total TDP-43 in serum samples from ALS and control donors. Red dashed line indicates the assay limit of detection (0.21 ng/mL). Statistical significance was assessed using a Mann-Whitney *U* test (*p* = 0.683). **(F)** Representative image of gastrointestinal tissue from an individual with ALS illustrating previously reported TDP-43 pathology in the luminal glands of the gastrointestinal tract (white arrows), supporting analysis of stool-derived samples. **(G)** Quantification of total (orange) and PNA-detected (purple) TDP-43 in stool samples from control individuals and patients with ALS. Control sample shows high levels of total TDP-43 with no detectable PNA-reactive species, whereas ALS samples show detectable PNA-reactive TDP-43 with reduced total TDP-43. **(H)** Comparison of total TDP-43 concentrations in stool samples from ALS and control groups. **(I)** Comparison of PNA-detected TDP-43 concentrations in stool samples, showing detectable pathological species in ALS samples but not in control.

Given emerging evidence of gastrointestinal involvement in ALS pathology, we further evaluated stool samples as a potential source of TDP-43 biomarkers. Histological evidence of TDP-43 pathology in the gastrointestinal tract has previously been reported in ALS [12], with an example shown here (**Figure 4F**), supporting the rationale for analysing stool-derived protein. Using the antibody-PNA ELISA configuration, stool samples from the control individual showed a high concentration of total TDP-43 with no detectable pathological PNA-reactive species. In contrast, stool samples from individuals with ALS consistently showed detectable PNA-reactive TDP-43 together with reduced levels of total TDP-43 (**Figure 4G**). Quantitative comparison confirmed reduced concentrations of total TDP-43 in ALS samples relative to controls (**Figure 4H**) and increased levels of aptamer-detected TDP-43 species in ALS samples, which were absent in the control sample (**Figure 4I**).

Together, these data demonstrate that the hybrid antibody-PNA ELISA can distinguish total and pathological TDP-43 species in biofluids and reveals differential detection profiles across CSF, serum, and stool samples from individuals with ALS.

#### Inverse correlation between ALSFRS and CSF pathological TDP-43 highlights early disease involvement and context-dependent biomarker utility

A significant inverse relationship was observed between ALS Functional Rating Scale (ALSFRS) scores and pathological TDP-43 levels detected in CSF (**Figure 5A**; **Table 1**). As ALSFRS scores decreased, indicating worsening disease severity, concentrations of pathological TDP-43 were also reduced. This pattern suggests that TDP-43 pathology, detected in the CSF, is more prominent in earlier stages of disease and may diminish as neurodegeneration progresses, either because the parenchymal TDP-43 pathology becomes increasingly large and insoluble/less diffusible or because there is a loss of pathology-affected neurons over time. This would explain why the four negative cases (below the LOD) in Figure 4B were negative, as they had the lowest ALSFRS scores.

**Figure 5.**
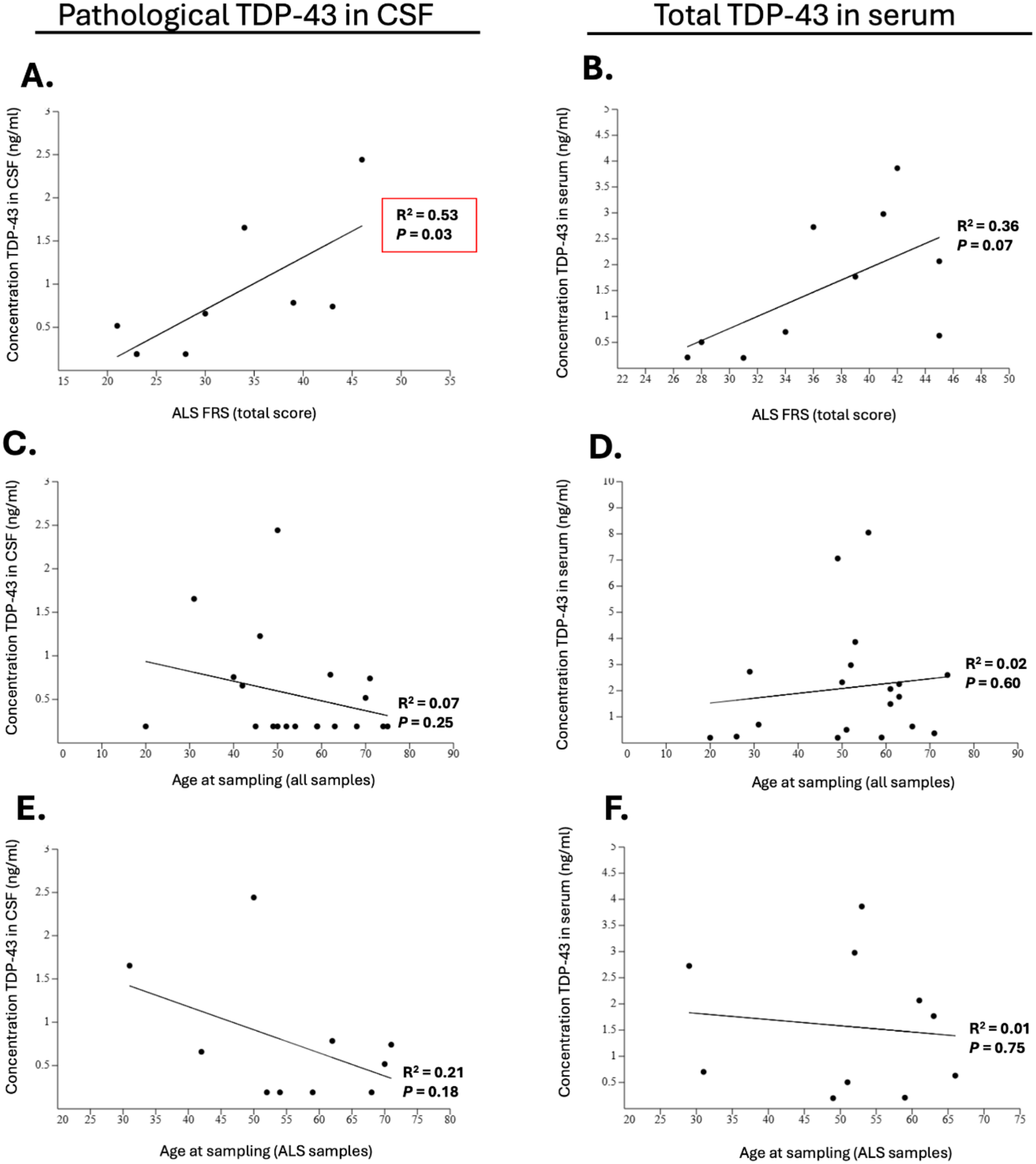
Inverse correlation between ALSFRS and CSF pathological TDP-43 highlights early disease involvement and context-dependent biomarker utility. **(A)** Pathological TDP-43 levels in CSF show a significant inverse correlation with ALSFRS score, with lower levels observed in patients with more advanced disease. **(B)** Total TDP-43 levels in serum demonstrate a similar but non-significant trend with ALSFRS. **(C–D)** No correlation between pathological TDP-43 in CSF (C) or total TDP-43 levels in serum (D) and age, in all samples. **(E–F)** No correlation between pathological TDP-43 in CSF (E) or total TDP-43 levels in serum (F) and age, in only ALS samples.

A similar trend was observed for total TDP-43 measured in serum (**Figure 5B**; **Table 2**), although this did not reach statistical significance. Importantly, no correlation was identified between either pathological or total TDP-43 levels and age across all samples or within ALS-only subgroups, in both CSF and serum (**Figures 5C–F**; **Table 1&2**). These findings indicate that the observed association between TDP-43 and ALSFRS is disease-specific rather than age-related.

## Discussion

Reliable detection of TDP-43 pathology across experimental platforms remains a significant challenge, limiting both mechanistic interrogation and translational progress in neurodegenerative disease research. In this study, we demonstrate that a high-affinity PNA-based aptamer enables sensitive, reproducible detection of TDP-43 across human cellular and tissue paradigms, while overcoming several fundamental limitations associated with antibody- and RNA aptamer-based approaches. Beyond sensitivity, the experimental simplicity of the PNA aptamer platform provides a practical advantage. The use of a directly conjugated probe enables a rapid staining protocol with reduced procedural complexity compared to antibody-based immunostaining, which often requires multiple incubation steps, secondary reagents, and extensive optimisation. This streamlined workflow improves reproducibility and accessibility, particularly for high-throughput or multi-site studies, and lowers the technical barrier for adoption across laboratories.

Importantly, the selectivity of the PNA aptamer for pathological TDP-43 does not depend on occupancy of the RNA recognition motifs (RRMs) by endogenous RNA. In contrast, the RNA aptamer achieves selectivity because physiological monomeric TDP-43 typically has its RRM domains occupied by bound RNA, preventing aptamer access. As a result, the RNA aptamer preferentially binds pathological TDP-43 species in which the RNA-binding surface is exposed. However, this selectivity is only maintained in fixed samples. In live or unfixed cells, the RNA aptamer can compete with endogenous RNA for binding to the RRM, enabling interaction with monomeric TDP-43 and thereby reducing its pathological selectivity. The PNA aptamer does not exhibit this limitation. Owing to its neutral backbone, the PNA probe is unable to effectively displace endogenous RNA from monomeric TDP-43 and therefore does not gain access to the RNA-occupied RRM of the physiological protein. Consequently, the PNA aptamer retains selectivity for pathological TDP-43 under native conditions, enabling detection in live cells and unfixed cellular preparations. This behaviour may reflect both the enhanced stability of the PNA backbone and preferential engagement of aggregated or misfolded TDP-43 species. The ability to label TDP-43 in unfixed cells substantially broadens the experimental utility of the probe, potentially enabling applications that are incompatible with fixation, including live-cell imaging, fluorescence-activated cell sorting (FACS), fluorescence-activated nuclei sorting (FANS), and the development of *in vivo* imaging agents such as PET tracers [13].

Our biofluid ELISA findings further extend the utility of the PNA aptamer platform beyond cellular and tissue-based assays. By integrating the PNA aptamer into a hybrid antibody-aptamer ELISA, we demonstrate the ability to distinguish total TDP-43 (predominantly physiological non-pathological TDP-43) from PNA aptamer-reactive (pathological) species in human biofluids, revealing differential detection patterns across CSF, serum and stool samples from individuals with ALS. Notably, pathological PNA-reactive TDP-43 species were detectable in CSF and consistently present in stool samples from ALS cases, whereas serum samples predominantly contained total TDP-43. These observations support the hypothesis that the PNA aptamer preferentially recognises disease-associated TDP-43 conformations and highlights the potential of this approach for biofluid-based biomarker development. Importantly, the detection of aptamer-reactive TDP-43 in stool, alongside reduced total TDP-43 levels, supports emerging evidence of gastrointestinal involvement in ALS pathology and identifies stool as a potentially accessible source of disease-relevant protein biomarkers. Together, these findings demonstrate that the PNA aptamer platform can be readily adapted to quantitative immunoassay formats and may enable new opportunities for minimally invasive monitoring of TDP-43 pathology in human disease.

The inverse correlation between ALSFRS and CSF pathological TDP-43 suggests that TDP-43 aggregation is an early feature of disease, potentially preceding significant functional decline. As disease progresses, the detectable levels of pathological TDP-43 in CSF decrease, which may reflect sequestration into insoluble, tissue-resident, aggregates or reduced release into biofluids. This temporal profile limits the utility of TDP-43 as a biomarker for monitoring treatment response or disease progression, as levels do not track linearly with clinical worsening. Instead, these data support its use in patient stratification and early diagnosis, where its strong positive predictive value for identifying TDP-43 pathology is most relevant. The absence of any association with age reinforces that these findings are specific to disease processes rather than confounded by normal aging. Furthermore, the lack of significant findings in serum highlights the importance of biofluid selection, with CSF and stool appearing to be a more sensitive matrix for detecting disease-relevant TDP-43 changes with the PNA aptamer. Overall, this work underscores the importance of defining the context of use for biomarkers in ALS, emphasizing that TDP-43 is better suited for diagnostic and stratification purposes rather than as a pharmacodynamic marker of therapeutic response.

The chemical and structural properties of PNAs further enhance their translational potential beyond *in vitro* and *ex vivo* applications. Compared with RNA aptamers, PNA aptamers exhibit superior stability, resistance to enzymatic degradation, and enhanced binding affinity, making them particularly attractive for *in vivo* applications [14]. These features support the future development of PNA-based imaging agents, including PET tracers, where probe stability, target affinity, and reproducibility are critical determinants of success. In this context, PNA-based probes may offer distinct advantages over antibodies, which often suffer from poor tissue penetration, immunogenicity, and unfavourable pharmacokinetics, and over RNA-based ligands, which are vulnerable to rapid degradation *in vivo*.

Several limitations of this study should be acknowledged. First, while the PNA aptamer robustly detects TDP-43 in human iPSC-derived models and mouse and human post-mortem tissue, the precise molecular species of TDP-43 recognised (e.g. post-translationally modified forms) were not systematically dissected and will require further biochemical validation. Second, although specificity was supported by the absence of signal in isogenic and control lines, broader validation across additional disease genotypes and neuropathological subtypes will be important to define the full scope of applicability. Third, *in vivo* performance and pharmacokinetic properties of the PNA probe were not assessed in this study and remain to be established for future imaging or diagnostic applications. Fourth, the biofluid ELISA studies should be considered proof-of-concept, demonstrating feasibility of aptamer integration into a quantitative immunoassay framework rather than immediate clinical utility; any diagnostic application will require rigorous validation within a clearly defined context of use, including analytical performance, cohort stratification, and prospective clinical evaluation. Finally, while fixation-free staining enables new experimental workflows, the compatibility of the probe with long-term live-cell imaging and functional perturbation assays was not explored and warrants further investigation.

Taken together, our findings establish a PNA aptamer-based platform for the selective detection of pathological TDP-43 across cellular, tissue, and biofluid contexts. The probe enables detection under native, non-stressed conditions, eliminates dependence on fixation, and can be readily adapted to both imaging and quantitative assay formats. These properties address several longstanding limitations of antibody- and RNA aptamer-based approaches and expand the experimental toolkit available for studying TDP-43 proteinopathy. Beyond its immediate application to ALS and related TDP-43 proteinopathies, this work demonstrates the broader utility of PNA-based molecular recognition platforms for detecting disease-associated protein conformations. The combination of target selectivity, chemical stability, and compatibility with live-cell and biofluid applications highlights the potential of PNA aptamers as versatile tools for biomarker development, molecular imaging, and mechanistic studies of neurodegenerative disease.

## Data Availability

All data produced in the present work are contained in the manuscript

## Acknowledgements

This work has been supported by an NIH TR01 (1R01NS127186) to JMG employing HS. Target ALS Early-Stage ALS Clinician Fellowship (FS-2023-ESC-S2) and an MND Primer award from LifeArc (11.12.2023) to JMG; a Target ALS Foundation award (BB-2022-C4-L2) to GGT, EZ, and JMG and an MNDA project grant employing FMW (Gregory/Apr24/2374-791); and an NHS Grampian Small Research Grant to FMW (SRG 24-16; GCA25107). CVV mouse work was support by CIHR Project Grant and ALS Canada/Brain Canada Discovery Grant. Studentship support for AD provided by ALS Canada/Brain Canada and CIHR (CIHR = Canadian Institutes of Health Research). GGT and EZ acknowledge support from the European Research Council (ERC) under the European Union’s Horizon 2020 research and innovation programme (grant agreement No. 855923, ASTRA). Funders had no role in study design, data collection, data analyses, interpretation, or writing the manuscript. The authors would like to thank (i) Target ALS for supplying CSF and serum biofluid samples, (ii) the University of Aberdeen Microscopy and Histology Core Facility in the Institute of Medical Sciences, and (iii) the NHS Grampian Biorepository staff.

## References

1. Neumann M, Sampathu DM, Kwong LK, Truax AC, Micsenyi MC, Chou TT, Bruce J, Schuck T, Grossman M, Clark CM, McCluskey LF, Miller BL, Masliah E, Mackenzie IR, Feldman H, Feiden W, Kretzschmar HA, Trojanowski JQ, Lee VM. Ubiquitinated TDP-43 in frontotemporal lobar degeneration and amyotrophic lateral sclerosis. Science. 2006 Oct 6;314(5796):130–3. doi: 10.1126/science.1134108. PMID: 17023659.

2. Liao YZ, Ma J, Dou JZ. The Role of TDP-43 in Neurodegenerative Disease. Mol Neurobiol. 2022 Jul;59(7):4223–4241. doi: 10.1007/s12035-022-02847-x. Epub 2022 May 2. PMID: 35499795.

3. Ivell R, Teerds K, Hoffman GE. Proper application of antibodies for immunohistochemical detection: antibody crimes and how to prevent them. Endocrinology. 2014 Mar;155(3):676–87. doi: 10.1210/en.2013-1971. Epub 2014 Jan 15. PMID: 24428532; PMCID: PMC3929726.

4. Worrall D, Ayoubi R, Fotouhi M, Southern K, McPherson PS, Laflamme C; NeuroSGC/YCharOS/EDDU collaborative group; ABIF Consortium. The identification of high-performing antibodies for TDP-43 for use in Western Blot, immunoprecipitation and immunofluorescence. F1000Res. 2023 Jun 20;12:277. doi: 10.12688/f1000research.131852.2. PMID: 37359785; PMCID: PMC10285334.

5. Song KM, Lee S, Ban C. Aptamers and their biological applications. Sensors (Basel). 2012;12(1):612–31. doi: 10.3390/s120100612. Epub 2012 Jan 9. PMID: 22368488; PMCID: PMC3279232.

6. Zacco E, Kantelberg O, Milanetti E, Armaos A, Panei FP, Gregory J, Jeacock K, Clarke DJ, Chandran S, Ruocco G, Gustincich S, Horrocks MH, Pastore A, Tartaglia GG. Probing TDP-43 condensation using an in silico designed aptamer. Nat Commun. 2022 Jun 23;13(1):3306. doi: 10.1038/s41467-022-30944-x. PMID: 35739092; PMCID: PMC9226187.

7. Spence H, Waldron FM, Saleeb RS, Brown AL, Rifai OM, Gilodi M, Read F, Roberts K, Milne G, Wilkinson D, O’Shaughnessy J, Pastore A, Fratta P, Shneider N, Tartaglia GG, Zacco E, Horrocks MH, Gregory JM. RNA aptamer reveals nuclear TDP-43 pathology is an early aggregation event that coincides with STMN-2 cryptic splicing and precedes clinical manifestation in ALS. Acta Neuropathol. 2024 Mar 5;147(1):50. doi: 10.1007/s00401-024-02705-1. PMID: 38443601; PMCID: PMC10914926.

8. Saarbach J, Sabale PM, Winssinger N. Peptide nucleic acid (PNA) and its applications in chemical biology, diagnostics, and therapeutics. Curr Opin Chem Biol. 2019 Oct;52:112–124. doi: 10.1016/j.cbpa.2019.06.006. Epub 2019 Sep 18. PMID: 31541865.

9. Gordon D, Dafinca R, Scaber J, et al. Single-copy expression of an amyotrophic lateral sclerosis-linked TDP-43 mutation (M337V) in BAC transgenic mice leads to altered stress granule dynamics and progressive motor dysfunction. Neurobiology of Disease. 2019;121:148–162. doi:10.1016/j.nbd.2018.09.024

10. Dubinski A, Ferdi A, Choughari M, Spence H, Adhikary A, Fauchon C, Touati M, Gagné M, Liu M, Peyrard S, Gregory J, Velde CV. TDP-43 pathology is linked to motor neuron loss and is independent of stress granules in vivo. bioRxiv [Preprint]. 2026 Apr 14:2026.02.11.705439. doi: 10.64898/2026.02.11.705439. PMID: 41727136; PMCID: PMC12919023.

11. Guo W, Naujock M, Fumagalli L, Vandoorne T, Baatsen P, Boon R, Ordovás L, Patel A, Welters M, Vanwelden T, Geens N, Tricot T, Benoy V, Steyaert J, Lefebvre-Omar C, Boesmans W, Jarpe M, Sterneckert J, Wegner F, Petri S, Bohl D, Vanden Berghe P, Robberecht W, Van Damme P, Verfaillie C, Van Den Bosch L. HDAC6 inhibition reverses axonal transport defects in motor neurons derived from FUS-ALS patients. Nat Commun. 2017 Oct 11;8(1):861. doi: 10.1038/s41467-017-00911-y. PMID: 29021520; PMCID: PMC5636840.

12. Pattle SB, O’Shaughnessy J, Kantelberg O, Rifai OM, Pate J, Nellany K, Hays N, Arends MJ, Horrocks MH, Waldron FM, Gregory JM. pTDP-43 aggregates accumulate in non-central nervous system tissues prior to symptom onset in amyotrophic lateral sclerosis: a case series linking archival surgical biopsies with clinical phenotypic data. J Pathol Clin Res. 2023 Jan;9(1):44–55. doi: 10.1002/cjp2.297. Epub 2022 Oct 13. PMID: 36226890; PMCID: PMC9732680.

13. Liu EY, Russ J, Cali CP, Phan JM, Amlie-Wolf A, Lee EB. Loss of Nuclear TDP-43 Is Associated with Decondensation of LINE Retrotransposons. Cell Rep. 2019 Apr 30;27(5):1409–1421.e6. doi: 10.1016/j.celrep.2019.04.003. PMID: 31042469; PMCID: PMC6508629.

14. Singh KR, Sridevi P, Singh RP. Potential applications of peptide nucleic acid in biomedical domain. Eng Rep. 2020 Sep;2(9):e12238. doi: 10.1002/eng2.12238. Epub 2020 Jul 24. PMID: 32838227; PMCID: PMC7404446.

